# Identification of Adverse Childhood Experiences Predictors, using Machine Learning techniques

**DOI:** 10.64898/2026.11.27.26369095

**Authors:** Rocío Artigas, Bernardo Krause, James Hamilton, Rolando de la Cruz

## Abstract

**Introduction:** Adverse Childhood Experiences (ACEs), such as abuse and neglect, increase the risk of chronic diseases, reduce life expectancy, and impact gene expression. Victims often delay help-seeking, and current tools may re-traumatize them, highlighting the need for non-invasive methods for early detection and intervention.

**Objective:** To train machine learning models, able to identify biomarkers of ACE exposure, using data from blood samples and clinical evaluations.

**Methods:** A data search was conducted using 26 Gene Expression Omnibus databases, focusing on studies having the keywords “Childhood Adverse Events” and “epigenetics.” Databases with known ACE exposure and methylome data, including abuse intensity, were prioritized. The dataset “DNA Methylation of African Americans from the Grady Trauma Project” (2019) was selected. Three classifiers: Logistic Regression, GLM, Decision Trees, DT, and Random Forest, RF, were trained to predict sexual abuse, followed by four models to assess abuse intensity (Multivariate Linear Regression, LM, xgBoost, DT, and RF).

**Results:** The study included 406 participants, with 188 ACE cases. ACE exposure was confirmed using the three mentioned classifiers, with GLM and RF achieving the highest accuracy (0.67 and 0.68). RF also showed the best sensitivity (0.65) and specificity (0.69). High PTSD scores were key in identifying ACE exposure. ACE intensity was assessed by training four different fitting models, as mentioned above, with Depression and GLM probabilities as the strongest predictors.

**Conclusion:** The sequential use of these models helps identify individuals needing urgent mental health support, offering an efficient approach to addressing ACEs and encouraging early intervention. By prioritizing high-risk individuals, it aims to improve outcomes and reduce long-term harm. These models enable early ACE detection, provide insights into biological factors, and support the development of targeted therapies to mitigate long-term health impacts.

**Registration:** https://www.ncbi.nlm.nih.gov/geo/query/acc.cgi?acc=GSE72680

## Introduction

Adverse Childhood Experiences (ACEs) refer to traumatic events during the first 18 years of life, including physical or psychological abuse, neglect, and maltreatment. These experiences have long-term detrimental effects on health, increasing the risk of chronic diseases, such as mood disorders, cancers, and cardiovascular diseases, while also shortening life expectancy [1,2]. ACEs often occur in combination, creating a cumulative burden on individuals and their families [3,4].

Retrospective self-report questionnaires, such as the Adverse Childhood Experiences questionnaire (ACE IQ) and the Childhood Trauma Questionnaire (CTQ), are commonly used to measure past ACEs. The ACE IQ consists of 10 questions, with each “Yes” answer scoring one point. These questions assess emotional, physical, and sexual abuse, neglect, and household dysfunction. The cumulative ACE score reflects the degree of stress experienced during brain development [2]. In contrast, the CTQ uses an 18-item scale with a 7-point Likert scale (1 = not at all traumatic, 7 = extremely traumatic) to evaluate the severity and frequency of various forms of abuse and neglect, providing an ecologically valid approach to studying the effects of childhood trauma [5].

Efforts to identify biological and molecular signatures of ACEs have gained traction [6,7], providing support for both psychological assessments and explanations of the long-term health consequences of early-life stress. Epigenetic markers, such as DNA methylation, have been proposed as mechanisms by which early experiences influence long-term physiological programming [8]. Research has shown that ACEs are linked to long-lasting changes in immune function, including increased systemic levels of pro-inflammatory mediators, such as CRP and IL-6 [9,10].

Different forms of childhood maltreatment impact specific brain regions and circuits [11,12]. Studies using functional MRI (fMRI) have revealed that genetic polymorphisms influence how the brain responds to fear, particularly in areas like the amygdala [13]. Additionally, ACEs are associated with a pro-inflammatory transcriptional profile in immune cells, including monocytes and T-cells [14–16]. However, there is currently no consensus on a specific epigenetic signature for ACEs, and findings vary depending on the type of maltreatment experienced.

Since over 70% of perpetrators are family members or acquaintances, ACE victims often suppress traumatic memories, sometimes taking decades before seeking help [17]. Traditional tools like surveys, questionnaires, or interviews can be invasive and retraumatizing, which contributes to underreporting—only 30% of cases are reported, and of those, only 16% result in a guilty verdict [18].

This underscores the need for non-invasive tools to identify individuals with ACE exposure, minimizing re-victimization. A method combining a simple blood sample, clinical evaluation, and machine learning (ML) techniques could help improve the management of healthcare professionals and tailor treatments for each patient [19,20].

The objective of this study is to develop mathematical models, trained using machine learning, to identify individuals who have experienced ACEs and assess the extent of their trauma.

## Materials and Methods

### Data Set Selection

Data search was conducted according to PRISMA guidelines [21] and was based on the selection of 26 GEO databases [22], under the keywords ACE and epigenetics, focusing on reports having available raw and meta-data, including methylomes and Childhood Trauma Questionnaire score (CTQ score) [23, 24]. In this way, GSE72680 was selected (“DNA Methylation of African Americans from the Grady Trauma Project”) [25]. Data features included: sex, age, Body Mass Index, ethnicity, DNA age, mood disorders and Post Traumatic Stress Disorder (PTSD) condition and treatments, immune cells counts, substance use, CTQ score, and abuse, in addition to current, cumulative, personal and network life stress, for 418 total observations.

### Semma Methodology

According to the Sample, Explore, Modify, Model and Assessment (Semma) methodology [26, 27], a representative ACE dataset was selected. Then, the exploratory analysis included data visualisation and descriptive statistics for the identification of eventual correlations between dependent and independent variables. Next, the data was processed and cleaned, and Differentially Methylated Regions (DMR) were identified [28, 29]. Two new variables were created: “Delta age” (difference between chronological and DNA ages), and “No treatment” (patients who didn’t receive any of the registered treatments). PTSD treatment variable was eliminated for lack of information, as well as cases in which sexual abuse condition was unknown (n=6). Finally, and based on machine learning techniques, classifiers and regression models were trained and validated aiming to predict sexual abuse and CTQ score respectively. For numerical variables, missing data was replaced by the mean, and for categorical ones, a new category was created. All the analyses were carried out using R-4.3.1 and RStudio 1.4.1103 versions [30, 31].

### Data Visualization and Descriptive Statistics

From the 412 included observations, 224 cases were negative, while 188 were positive, for sexual abuse condition (y). Females show a higher proportion of sexual abuse compared to men. Abused cases (ACE group) showed fewer CD4 T cells counts, higher CTQ, and Current Stress scores, and mood disorders treatments (**Supplementary Figure1)**. A Chi-squared test was carried out between categorical variables and y, in which ethnicity was the only independent resultant variable, **Supplementary Table1**. For numerical features, correlation tests were performed, where weak correlations were found between most of them.

### Training and Testing of Classifiers, for sexual abuse (y) prediction

Classifiers were trained using three machine learning techniques: Logistic Regression (GLM), Decision Trees (DT), and Random Forest (RF) [32,33], validated by cross-validation. The dataset was split into a 70% training set and 30% validation set, with up-sampling to balance positive and negative cases in the training set.

-**GLM:** Logistic Regression used a sigmoid function to predict probabilities and classify labels [34]. Two models were trained: one with age and DNA age (27 predictors) and another with Delta age (26 predictors). The best GLM model was selected based on AIC and validated through cross-validation. Performance metrics (accuracy, sensitivity, specificity, AUC, F-score) were calculated from confusion matrices.

-**Decision Trees (DT):** The DT algorithm created a tree structure using if-then rules to classify data [35,36]. The complexity parameter (cp) was chosen to minimize error, and the tree was pruned to improve predictions. Sensitivity and accuracy were calculated from the final model.

**-Random Forest (RF):** RF used multiple decision trees trained on various data subsets, with final predictions based on majority votes [37,38]. The number of trees was set to ensure reliable predictions, and the node size was adjusted to minimize Out of Bag (OOB) error. Feature importance was ranked according to correlation with the target variable.

**Data Normalisation:** numerical data was normalised using the min-max norm scale, minimising the importance of outliers. As a result, each variable was rescaled in the range between 0 and 1 [39].

**Differential Methylation Analysis (DMA):** a DDBB including the B values of each one of the 412 patients was constructed based on the Illumina 450k chip [40] raw methylation values. Then, the CoMeBack tool [28], reduced the data to Differentially Methylated Regions (DMRs), and Limma package [41] delivered Differentially Methylated CpG sites (DMCs). Finally, univariate linear regressions were performed between each DMC and log10CTQ score, aiming to identify those DMCs with p values < 0.05, representing the ACE group most altered DNAm sites.

### Regression Models Training for CTQ score (y2) prediction

**-Explanatory Models** [42]: 26 clinical variables together with the 27 significative DMCs were modelled using the Stepwise method, aiming to find out the best explanatory Multiple Linear regression Model (LM). Beta estimators, p values, R2, RMSE, MAE, and MAPE were computed for the principal predictors. A multicollinearity analysis was also performed to discard strong correlations between predictors. PTSD and No treatment variables were not included in this analysis, because of their high correlation with y2. The same 53 features were used to run a xgBoost (xg), followed by the obtention of the corresponding Sharply values [43], pre pruned and pruned DT, and RF models. To discard overfitting of the models, a k-fold cross validation step was performed with k =10 [44, 45]. Metrics were used to compare models’ performances.

**-Predictive Models:** xg, DT, and RF models’ significant predictors, were included as inputs on the training of 3 new LM models (LM_xg, LM_DT, LM_RT, respectively). Final predictors, metrics and VIF factors were obtained, and results were compared.

**Models Sequential use:** the developed classifiers were trained using the original data. Then, the GLM model’s resultant predictions were used as inputs for the explanatory models’ training. Furthermore, the predictive models were trained including only the explanatory models’significative variables. In this way, the present study delivers classifiers and predictive models that could be used sequentially: the first ones for ACE identification, and the second ones for predicting ACE extent **(Figure 1)**.

**Figure 1:**
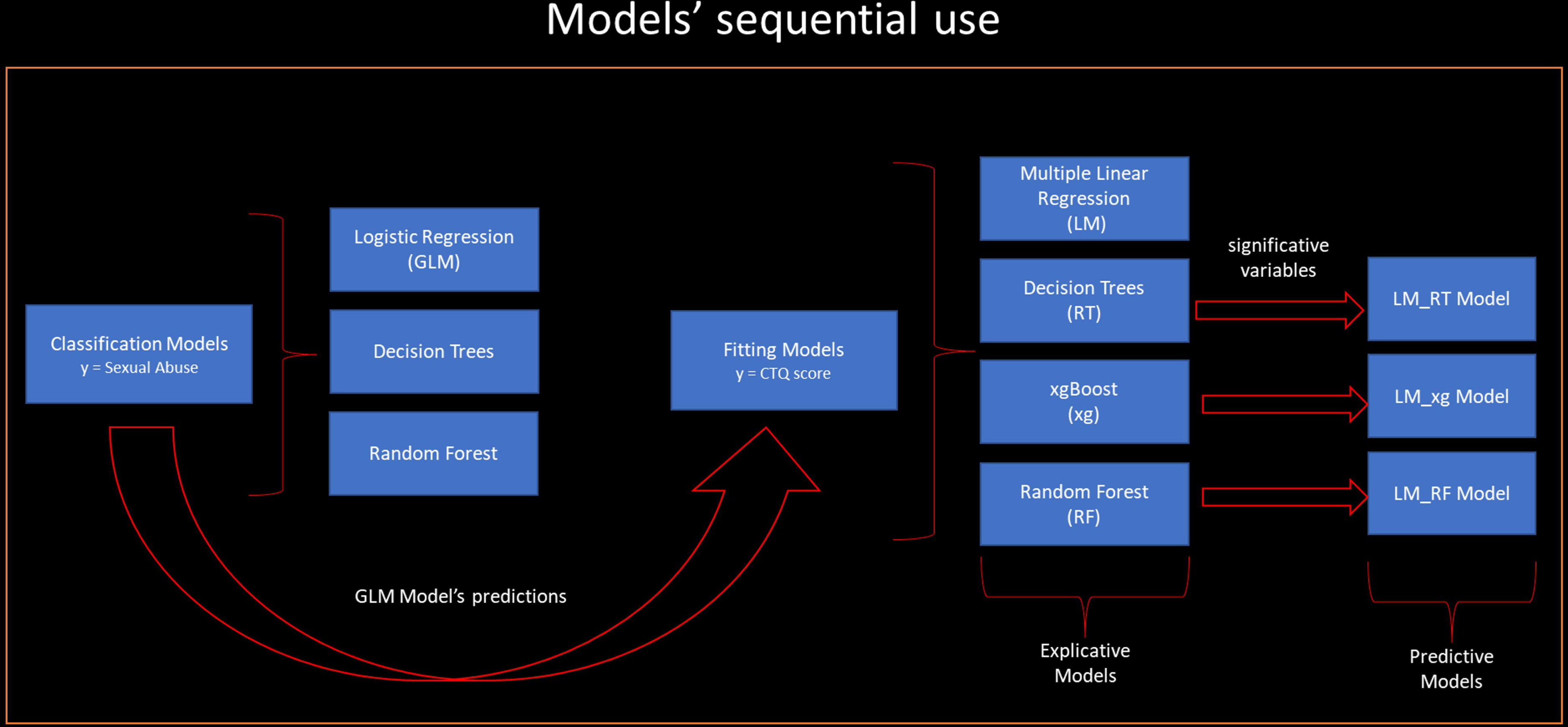
Models’ sequential use. Classifiers were trained using ACE and control conditions, based on the original dataset. Then, GLM model’s resultant predictions were used for explanatory models’ training. Finally, predictive models were trained including only explanatory models’ significative predictors.

## Results

The current section presents the best ACE resultant predictors, and compares the 3 trained classifiers (GLM, DT, and RF). This DMCs, resulting from the DMA. Finally, the best CTQ scores´predictors, delivered by each one of the trained Regression Models (LM, xg, RT and RF), are identified and compared using the Explanatory Models, and confirmed by the Predictive Models.

### 1. Classifiers for ACE Identification

Three machine learning techniques (GLM, DT, RF) were used to train classifiers for ACE identification.

**-GLM Model:** The best model, using 27 predictors (including age, PTSD, current stress, male sex, and monocyte counts), yielded an AIC of 434.83. Significant predictors included PTSD (risk factor), current stress (risk factor), male sex (protective factor), and monocytes (protective factor). The optimal cutoff for the training and validation sets was 0.566 and 0.567, respectively **(Table1)**. Accuracy, sensitivity, specificity, and F-score were calculated, showing performance metrics of 0.71 vs 0.67 for accuracy, 0.58 vs 0.53 for sensitivity, and 0.83 vs 0.80 for specificity in the training and validation sets, respectively **(Table2)**. The AUC for the ROC curves was 0.766 and 0.67 for training and validation, respectively.

**-Decision Tree (DT):** The decision tree identified PTSD values > 21 as indicative of ACE exposure. Other conditions like life stress > 8, CD4 T cell counts < 0.19, and B cell counts > 0.044 also contributed to ACE classification **(Figure 2a)**. Metrics for accuracy and sensitivity were 0.76 vs 0.57 and 0.81 vs 0.61 for training and validation sets, respectively **(Table2)**. The chosen complexity parameter was cp=0.017.

**Figure 2:**
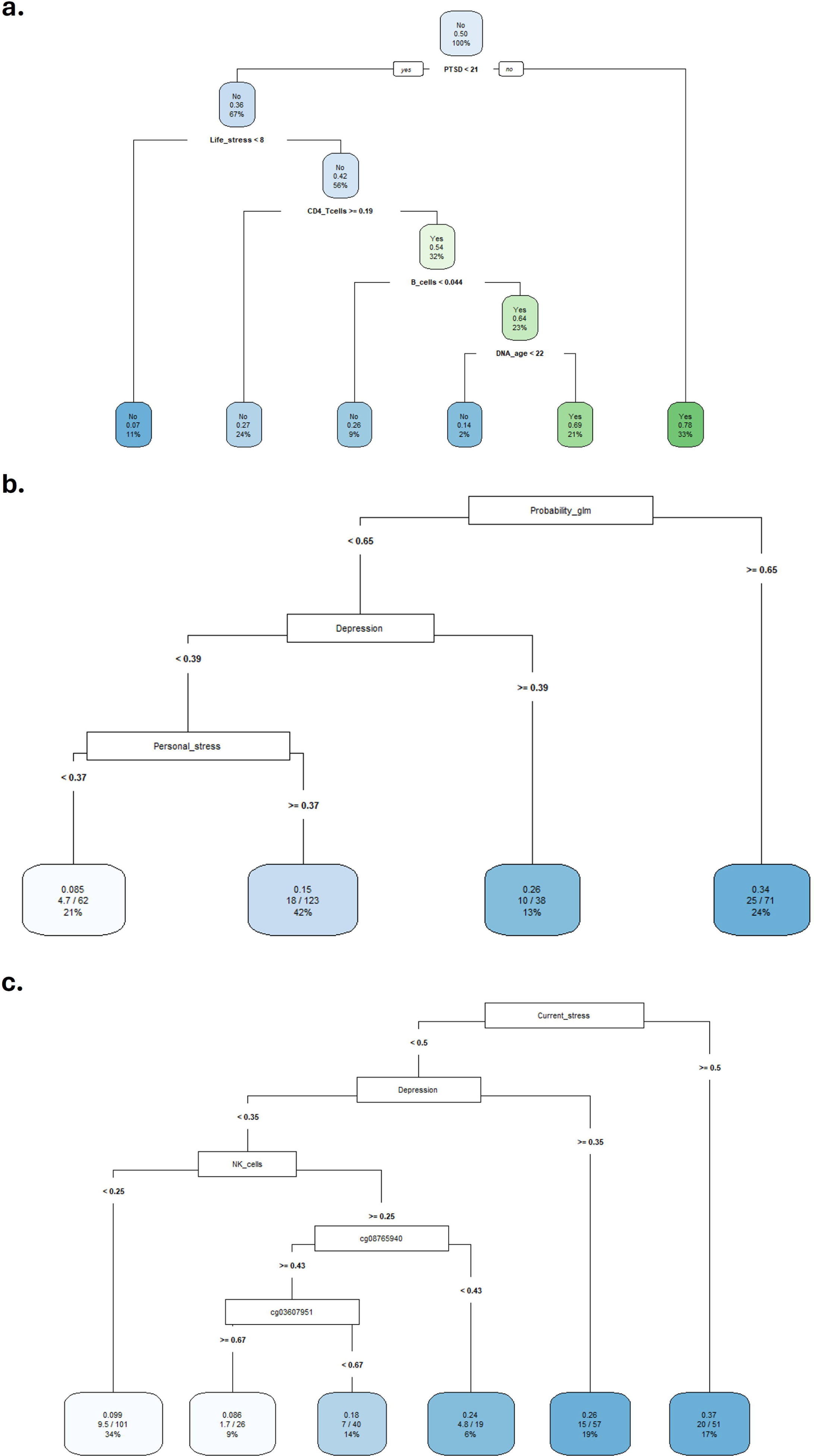
Decision Trees. Classification and regression pruned trees, to predict sexual abuse and CTQ score, respectively. **a**. the resultant classification tree shows that cases with PTSD values > 21 are classified as ACE, whereas a PTSD condition < 21 probably represent cases that did not have EA experiences, unless they have a life stress >8, CD4 T Cells count < 0.19, a B Cells count > 0.044 and a DNA age > 22. **b**. after pruning the first obtained regression tree, this model shows us that having a GLM probability > 0.65 is associated with high CTQ scores, as well as having a GLM probability< 0.65 together with depression values > 0.39. **c.** Pruned tree obtained based on GLM group prediction. Interestingly, NK cells > 0.25 appears as a risk factor.

**-Random Forest (RF):** Key predictors for ACE occurrence were PTSD, life stress, personal stress, depression, and current stress. The model’s performance was assessed with n=100 trees, a node size of 61, and OOB error of 0.29 for the training set and 0.32 for the validation set.

**Classifiers Comparison:** GLM and RF showed the best accuracy, with RF outperforming in terms of sensitivity and specificity **(Table3)**. PTSD emerged as the most important predictor across all models.

### 2. Differentially Methylated CpG Sites (DMCs)

From 450,000 initial probes, 24,759 Differentially Methylated Regions (DMRs) were identified, and 1,267 Differentially Methylated CpG sites (DMCs) were found. Of these, 27 DMCs were significantly correlated with CTQ scores, representing the most altered DNA methylation sites associated with ACE.

### 3. Regression Models for CTQ Score Prediction

Regression models were divided into two categories: Explanatory Models (to identify factors underlying CTQ scores) and Predictive Models (which predict CTQ scores based on significant explanatory predictors).

**3a. Explanatory Models:** Using the Probability GLM as input, the following regression models were trained:

**-Linear Regression (LM):** The significant predictors of CTQ score included Probability GLM, depression, current stress, depression treatment (risk factors), and anxiety treatment along with 4 DMCs (protective factors) **(Table 1)**. Performance metrics showed R² of 0.37 vs 0.18, RMSE of 14.41 vs 17.62, MAE of 10.84 vs 13.02, and MAPE of 0.26 vs 0.31 for training vs validation sets, respectively. All variance inflation factors (VIF) were below 2.18, indicating no multicollinearity **(Table 3)**.

**Table 1:** Linear models’ principal predictors.

|  | **Variable** | **Beta** | **p** | **VIF<sup>(d)</sup>** |
|---|---|---|---|---|
| GLM<sup>(a)</sup> | PTSD<sup>(c)</sup> | 0,056 | 6,38E-08 | 1,1 |
|  | Current Stress | 0,228 | 3,37E-05 | 1,061 |
|  | SexMale | -0,624 | 0,026 | 1,04 |
|  | CD4_Tcells | -5,42 | 0,009 | 1,186 |
|  | Monocytes | -9,3 | 0,058 | 1,209 |
| LM<sup>(b)</sup> | Probability_glm | 0,191 | 5,87E-04 | 2,176 |
|  | Depression | 0,213 | 1,20E-05 | 1,369 |
|  | Current Stress | 0,202 | 0,004 | 1,801 |
|  | cg03607951 | -0,097 | 8,40E-02 | 1,027 |
|  | cg08765940 | -0,102 | 0,03 | 1,127 |
|  | cg07740110 | -0,125 | 0,017 | 1,143 |
|  | cg01229452 | 0,137 | 0,004 | 1,101 |
|  | cg19402371 | -0,093 | 0,069 | 1,114 |
|  | Anxiety_treatment | -0,055 | 0,075 | 1,384 |
|  | Depression_treatment | 0,056 | 0,013 | 1,338 |

<sup>(a)</sup> GLM = Logistic Regression Model (y=abuse), <sup>(b)</sup> LM = Multivariate Linear Regression (y=CTQ score), <sup>(c)</sup>PTSD = Post Traumatic Stress Disorder, <sup>(d)</sup> VIF = Variance Inflation Factor.

**Table 2:** Classification models’ confusion matrices.

| **Logistic Regression** | **Training set (n=360)** |  |  | **Validation set (n=82)** |  |  | **Predictions** |
|---|---|---|---|---|---|---|---|
|  |  | No | Yes | No | Yes |  |  |
|  | No | 150 | 75 | 35 | 18 | No |  |
|  | Yes | 30 | 105 | 9 | 20 | Yes |  |
| **Decision Trees** |  | No | Yes | No | Yes |  |  |
|  | No | 130 | 35 | 24 | 15 | No |  |
|  | Yes | 50 | 145 | 20 | 23 | Yes |  |
| **Random Forest** |  | No | Yes | No | Yes |  |  |
|  | No | 122 | 40 | 33 | 9 | No |  |
|  | Yes | 53 | 108 | 15 | 17 | Yes |  |
|  | **Observations** |  |  |  |  |  |  |

**Table 3:** Comparative Table.

| **Classification Models<sup>(a)</sup>** | **Accuracy** |  | **Sensitivity** |  | **Specificity** |  | **F-Score** |  | **AUC<sup>(b)</sup>** |  |  |
|  | **train** | **test** | **train** | **test** | **train** | **test** | **train** | **test** | **train** | **test** |  |
|---|---|---|---|---|---|---|---|---|---|---|---|
| Logistic Regression | 0,71 | 0,67 | 0,58 | 0,53 | 0,83 | 0,8 | 0,69 | 0,61 | 0,77 | 0,67 |  |
| Decision Trees | 0,76 | 0,57 | 0,81 | 0,61 | 0,72 | 0,55 | 0,77 | 0,57 | 0,76 | 0,58 |  |
| Random Forest | 0,72 | 0,68 | 0,73 | 0,65 | 0,7 | 0,69 | 0,7 | 0,59 | 0,77 | 0,57 |  |
| **Regression Models<sup>(c)</sup>** | **R<sup>2(d)</sup>** |  |  | **RMSE<sup>(e)</sup>** |  |  | **MAE<sup>(f)</sup>** |  |  | **MAPE<sup>(g)</sup>** |  |
|  | **train** | **test** | **k-fold<sup>(h)</sup>** | **train** | **test** | **k-fold** | **train** | **test** | **k-fold** | **train** | **test** |
| Multiple Linear Regression | 0,37 | 0,18 | 0,26 | 14,41 | 17,62 | 16,37 | 10,84 | 13,02 | 12,52 | 0,26 | 0,31 |
| xgboost | 0,54 | 0,29 | NA | 12,76 | 16,11 | NA | 9,6 | 12,26 | NA | 0,22 | 0,29 |
| Decision Trees | 0,27 | 0,16 | 0,16 | 15,54 | 17,64 | 17,11 | 11,56 | 13,13 | 13,01 | 0,26 | 0,32 |
| Random Forest | 0,65 | 0,25 | 0,33 | 12,14 | 16,62 | 15,43 | 8,91 | 12,9 | 11,59 | 0,2 | 0,3 |

<sup>(a)</sup>y = sexual abuse, <sup>(b)</sup>AUC = Area under the Curve, <sup>(c)</sup>y = CTQscore, <sup>(d)</sup>R<sup>2</sup> = correlation coefficient, <sup>(e)</sup>RMSE = Root Mean Square Error, <sup>(f)</sup> MAE = Mean Absolute Error, <sup>(g)</sup>MAPE = Mean Absolute Percentage Error, <sup>(h)</sup>k-fold cross validation, with k = 10.

**-xgBoost:** This model identified Probability GLM, depression, current stress, personal stress, and 3 DMCs as the principal predictors of CTQ score. The SHAPLY values indicated that these features had a direct association with ACE. Performance metrics were R² of 0.54 vs 0.29, RMSE of 12.76 vs 16.11, MAE of 9.6 vs 12.26, and MAPE of 0.22 vs 0.29 for training vs validation sets, respectively **(Table 3)**.

**-Regression Trees (RT):** The pruned regression tree showed that a GLM probability > 0.65 was linked to high CTQ scores **(Figure 2)**. Other conditions, like depression and personal stress, further influenced the CTQ score. Performance metrics were R² of 0.27 vs 0.16, RMSE of 15.55 vs 17.54, MAE of 11.56 vs 13.13, and MAPE of 0.26 vs 0.32 for training vs validation sets **(Table 3)**.

**-Random Forest (RF):** The primary predictors for CTQ score were GLM probability, depression, current stress, and 2 DMCs. The metrics were R² of 0.65 vs 0.25, RMSE of 12.14 vs 16.62, MAE of 8.91 vs 12.90, and MAPE of 0.20 vs 0.30 for training vs validation sets **(Table 3)**.

**Explanatory Models Comparison:** xgBoost and RF provided the highest R² and the lowest MAPE values, demonstrating better predictive power. All models showed no overfitting based on k-fold cross-validation (k=10) **(Table 3)**.

**3b. Predictive Models:** The Predictive Models used the significant predictors identified in the Explanatory Models to forecast CTQ scores:

**-Common Predictors:** Depression, current stress, one DMC (cg19402371), and Probability GLM were the four most important predictors across all predictive models.

**-Performance Comparison:** The results and respective performance metrics are summarized in **Supplementary Tables 2 and 3**, demonstrating that all models, including xgBoost, Regression Trees, and RF, performed well in predicting CTQ scores.

## Discussion

The present study proposes machine learning (ML)-trained predictive models as innovative tools for identifying Adverse Childhood Experiences (ACEs) and their intensity. This approach offers an alternative to traditional questionnaires and interviews, helping to avoid re-victimization while providing objective evidence for judicial proceedings. The models can also aid in prioritizing patients based on the severity of their ACE exposure, by using a combination of clinical evaluation and blood samples.

The primary goal of this research is to identify key predictors of ACEs and deepen our understanding of their long-term effects on health, including immunological and genetic alterations. By integrating biological markers, clinical data, and ML algorithms, the study highlights the profound impact of ACEs on later life outcomes and the potential for these models to detect past trauma more accurately. Specifically, Random Forest (RF) and Logistic Regression models were tested to assess ACE exposure, using DNA methylation patterns and clinical data. This approach addresses the limitations of self-reported data, which is often biased or incomplete [46,47].

The developed ACE classifiers were aligned with the chronic stress profile typical of individuals with ACE exposure. Machine learning models such as Generalized Linear Models (GLM), Decision Trees (DTs), and Random Forest (RF) identified post-traumatic stress disorder (PTSD) and stress levels as primary risk factors for ACEs. Moreover, T CD-4 cell counts were identified as protective factors across all ML models. Among the models tested, RF provided the best predictive metrics, making it the top candidate for future testing on additional cohorts.

The research also emphasizes the role of DNA Methylation Changes (DMCs) as significant indicators of ACE exposure. DMCs provide insight into the epigenetic mechanisms underlying ACEs and their long-term effects on health, particularly in immune function and inflammatory processes [8]. The study found that several genes were downregulated in ACEs, with TMEM190 (associated with hematopoietic cell differentiation), IFI44L (linked to virus defense response), and IGSF9B (involved in interneuron regulation) emerging as particularly significant **(Supplementary Table4)**. These findings support the idea that ACE exposure leads to enduring changes in the nervous, endocrine, and immune systems, and highlights the predominance of hypomethylated sites in ACE contexts [48,49].

However, challenges remain in the specificity of epigenetic markers, as other environmental factors may influence DNA methylation patterns. The lack of consensus on a universal ACE epigenetic profile and the intergenic nature of many methylation changes complicates the use of these markers in clinical settings [50].

The study also developed models to predict ACE intensity, revealing how ACEs lead to long-term stress response impairments. Models such as LM, DTs, xgBoost, and RF identified the probability delivered by the GLM model as a key predictor of ACE intensity. Other significant predictors included depression, stress levels, and hypermethylated CpG sites. These findings were corroborated by additional training of xgBoost, DTs, and RF models, further establishing these factors as important predictors of ACE intensity.

### Conclusions

The ML classifiers developed in this study demonstrated a strong ability to correctly identify most ACE cases, with RF showing the greatest sensitivity, which is crucial for minimizing false negatives. The main predictors of ACE exposure were stress levels and immune system cell counts, while depression, stress, and DNA methylation sites were significant predictors of ACE intensity.

The models can be used sequentially, first to classify ACE cases and then to predict ACE intensity based on the information obtained. This dual approach could prioritize patients who require urgent care based on clinical evaluations and blood samples, potentially improving mental health support.

This research integrates ML with epigenetic data to identify and quantify the impact of ACEs, offering a promising tool for early detection, which is essential for timely intervention. Furthermore, the study provides new insights into the biological underpinnings of ACEs, which could inform the development of targeted therapies to mitigate their long-term effects.

The study also highlights the need for non-invasive diagnostic tools that avoid re-traumatizing individuals [51]. The proposed method of using blood tests and clinical evaluations to detect ACEs could revolutionize the diagnostic approach, making it less invasive and more accessible.

In conclusion, while the models show significant promise, further research is necessary to refine these tools, enhance their accuracy, and ensure they are adaptable in diverse clinical settings. Future work should focus on integrating these models into standard healthcare practices, providing holistic and non-invasive care for individuals with a history of ACEs. This study represents a significant step forward in understanding the lasting impact of ACEs through innovative, multidisciplinary approaches.

## Funding

The present work was funded by Centro de Investigacion del Abuso y la Adversidad Temprana, CUIDA-UC, Pontificia Universidad Católica de Chile, and Facultad de Ingeniería y Ciencias, Universidad Adolfo Ibáñez.

## Conflicts of interest

All the authors declare no conflicts of interest.

## Data sharing

Used databases will be available upon request.

## Codes sharing

Used codes will be available upon request.

## Ethics approval

All procedures that were performed to generate the data used in this study, were approved by the Institutional Review Boards of the Emory University School of Medicine and Grady Memorial Hospital (IRB00002114) [25].

## Data Availability

All data produced are available online at: https://www.ncbi.nlm.nih.gov/geo/query/acc.cgi?acc=GSE72680

## Notes

### Competing Interest Statement

The authors have declared no competing interest.

### Author Declarations

https://www.ncbi.nlm.nih.gov/geo/query/acc.cgi?acc=GSE72680

