## Supplementary material for "Identification of Adverse Childhood Experiences Predictors, using Machine Learning techniques": Suplementary Material: SupplementalMaterial_ArtigasR_ACE&ML_medrxiv2026.docx

**Supplemental Material**

**Contents:**

**- Supplementary Figure1:**

Data visualization of predictors that showed to be more associated with the independent variable (y=sexual abuse).

- **Supplementary Table 1:**

Chi Square Tests.

- **Supplementary Figure2:**

Principal CTQ score’s predictors, in orden of importance, according to xgBoost and Random Forest models.

**- Supplementary Table 2:**

Predictive models' principal predictors.

**- Supplementary Table3:**

Predictive models' comparative table.

**- Supplementary Table4:**

Most significative CpG sites

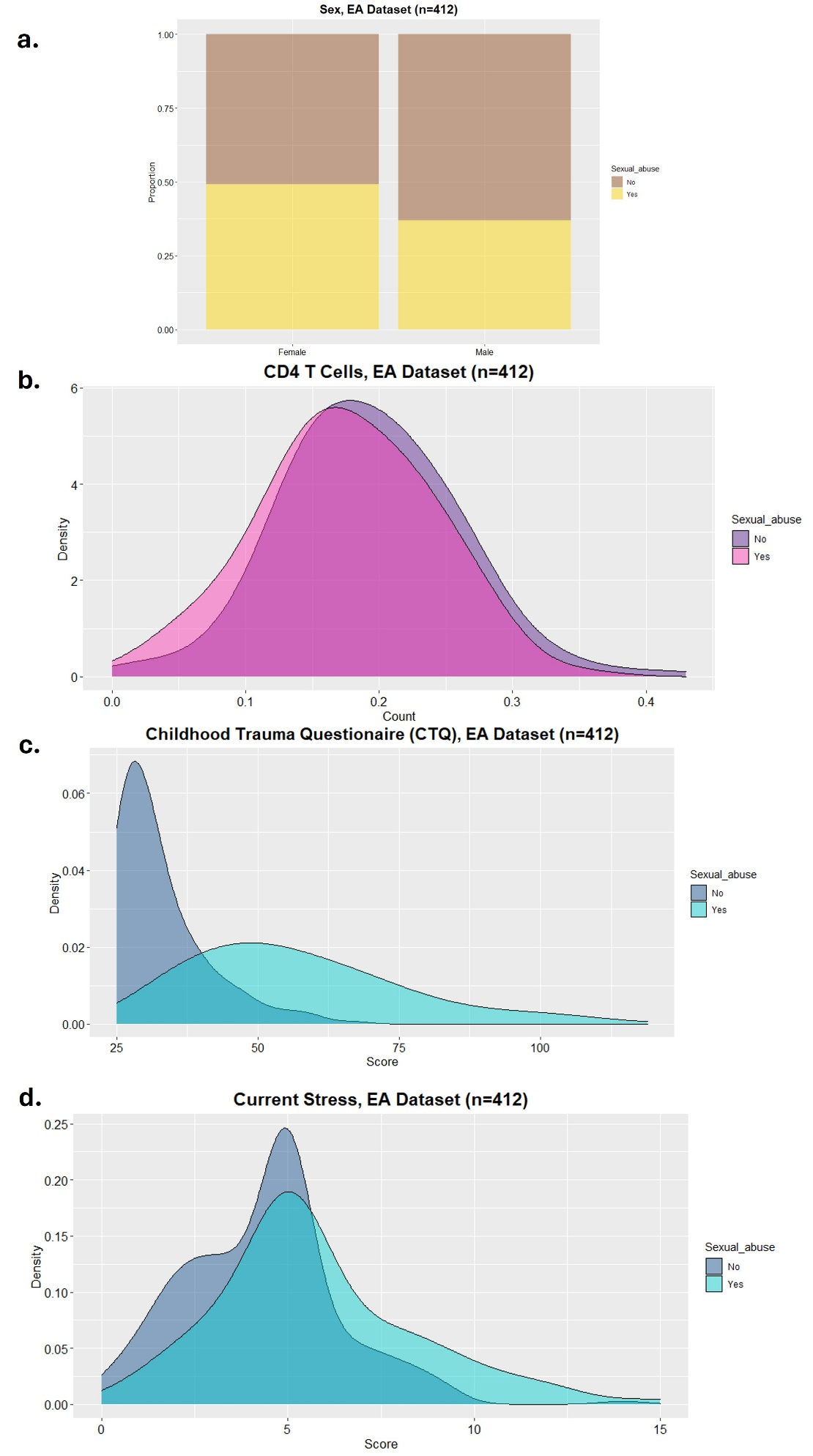
**Supplementary Figure1: Data visualization of predictors that showed to be more associated with the independent variable (y=sexual abuse).** It can be seen that females have more ACE exposure than males, **a.**, while CD4T cells are counts are lower in the ACE group, **b.** Both CTQ score **c.**, and Current Stress highest values, **d.**, are associated with y.

| **Supplementary Table 1: Chi Square Tests** | | |
| --- | --- | --- |
| **(Sexual Abuse and cathegorical variables dependency)** | | |
| **Variable** | **p value** | **Dependency** |
| Bipolar Treatment | 0,002864 | yes |
| No Treatment | 0,007769 | yes |
| Anxiety Treatment | 0,01651 | yes |
| Sex | 0,03244 | yes |
| Depression Treatment | 0,06673 | yes |
| Ethnicity | 0,466 | no |

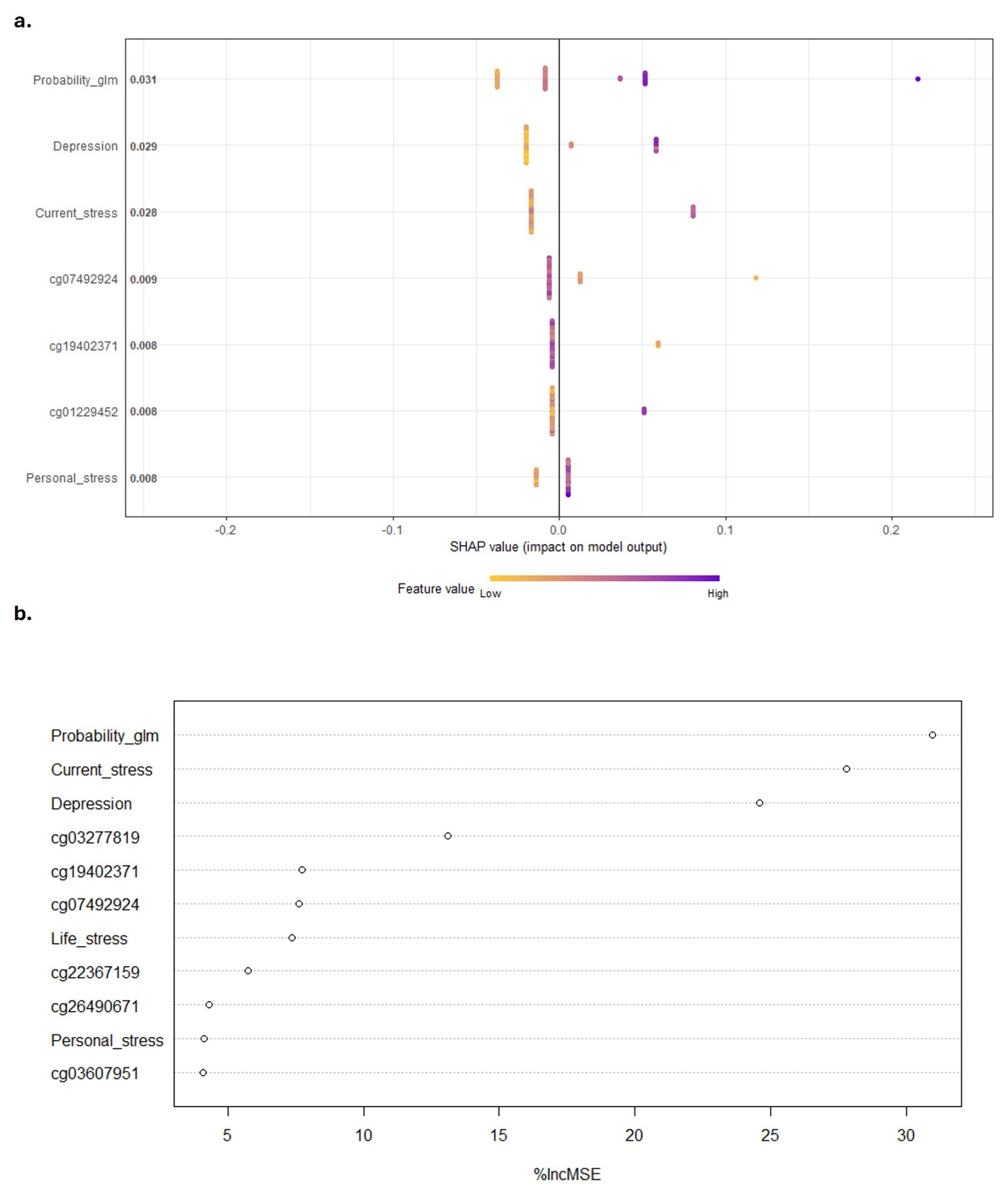

**Supplementary Figure2: Principal CTQ score’s predictors, in orden of importance, according to xgBoost and Random Forest models (a and b respectively).** It can be noticed that, in both models, Probability_glm, Current _stress and Depression are among the three most important predictors, followed by CpG sites, such as cg07492924 and cg19402371.

| **Supplementary Table 2: Predictive models' principal predictors** | | | | |
| --- | --- | --- | --- | --- |
|  | **Variable** | **Beta** | **p** | **VIF ^(a)^** |
| LM_xgs^(b)^ | Depression | 0,226 | 1,22E-06 | 1,227 |
|  | Current_stress | 0,234 | 2,39E-04 | 1,458 |
|  | cg19402371 | -0,083 | 0,082 | 1,049 |
|  | Group | 0,082 | 0,001195 | 1,656 |
| LM_RTs^(c)^ | Depression | 0,292 | 2,20E-10 | 1,073 |
|  | Current_stress | 0,333 | 1,85E-08 | 1,07 |
|  | cg08765940 | -0,158 | 0,00332 | 1,003 |
| LM_RFs^(d)^ | Depression | 0,203 | 1,38E-05 | 1,26 |
|  | Life_stress | 0,091 | 0,092 | 1,538 |
|  | Current_stress | 0,178 | 0,012 | 1,881 |
|  | cg22367159 | -0,12 | 0,014 | 1,05 |
|  | cg07634645 | 0,087 | 0,095 | 1,277 |
|  | cg19402371 | -0,112 | 0,027 | 1,179 |
|  | Group | 0,077 | 0,002 | 1,664 |
| (a) VIF = Variance Inflation Factor , (b) LM_xgs = Linear Regression based on xgBoost principal predictors, | | | | |
| (c) LM_RTs = Linear Regression based on Regression Trees principal predictors | | | | |
| (d) LM_RFs = Linear Regression based on Random Forest principal predictors | | | | |

| **Supplementary Table3: Predictive models' comparative table** | | | | | | | | |
| --- | --- | --- | --- | --- | --- | --- | --- | --- |
|  | **R2^(a)^** | | **RMSE^(b)^** | | **MAE^(c)^** | | **MAPE^(d)^** | |
|  | **train** | **test** | **train** | **test** | **train** | **test** | **train** | **test** |
| LM_xgs^(e)^ | 0,297 | 0,185 | 14,791 | 19,241 | 11,086 | 13,316 | 0,265 | 0,272 |
| LM_RTs^(f)^ | 0,249 | 0,212 | 16,2 | 15,251 | 12,185 | 11,699 | 0,236 | 0,248 |
| LM_RFs^(g)^ | 0,322 | 0,239 | 14,528 | 18,734 | 10,756 | 12,978 | 0,256 | 0,265 |
| (a) R² = correlation coefficient, (b) RMSE = Root Mean Square Error,(c) MAE = Mean Absolute Error, | | | | | | | | |
| (d) MAPE = Mean Absolute Percentage Error, (e) LM_xgs = Linear Regression based on xgBoost principal predictors, | | | | | | | | |
| (f) LM_RTs = Linear Regression based on Regression Trees principal predictors, | | | | | | | | |
| (g) LM_RFs = Linear Regression based on Random Forest principal predictors | | | | | | | | |

| **Supplementary Table4: Most significative CpG sites** | | | | | | | | | | |
| --- | --- | --- | --- | --- | --- | --- | --- | --- | --- | --- |
| **CpG site** | **Gene Name** | **Gene Function** | **LM^(1)^** | **xgBoost** | **RT^(2)^** | **RF^(3)^** | **lm_xgs^(4)^** | **lm_rts^(5)^** | **lm_rfs^(6)^** | **ACE correlation** |
| cg19402371 | TMEM190 | hematopoietic cell differentiation | x | x |  | x | x |  | x | inverse |
| cg03607951 | IFI44L | defense response to virus | x |  | x | x |  |  |  | inverse |
| cg08765940 | IGSF9B | interneuron inhibitor regulation | x |  | x |  |  | x |  | inverse |
| cg01229452 | CHRNB1 | muscle acetylcholine receptor | x | x |  |  |  |  |  | direct |
| cg07492924 | LOC100134368 | lnc RNA gene |  | x |  | x |  |  |  | inverse |
| cg22367159 |  |  |  |  |  | x |  |  | x | inverse |
| cg07740110 | TRPV3 | temperature sensation and vasoregulation | x |  |  |  |  |  |  | inverse |
| cg03277819 | NINJ2 | neurite outgrowth and nerve regeneration |  |  | x |  |  |  |  | inverse |
| cg26490671 | PTPRN2 | insulin secretion regulation |  |  |  | x |  |  |  | inverse |
| cg07634645 | PLBD1 | phospholipid catabolic process |  |  |  |  |  |  | x | direct |
| (1)LM = Multiple Linear Regression explanatory model, (2)RT = Decision Tree explanatory model, (3)RF = Random Forest explanatory model, | | | | | | | | | | |
| (4)lm_xgs = xgBoost predictive model, (5)lm_rts = Decision Tree predictive model, (6)lm_rfs = Random Forest predictive model | | | | | | | | | | |
